# Peripheral Blood Eosinophil Percentage and Small Liver Fluke Infection: A Community-Based Survey around Thac Ba Lake, Northern Vietnam

**DOI:** 10.64898/2026.12.17.26370811

**Authors:** Quang Thieu Nguyen, Quang Vinh Hoang, Trung Dung Do, Dinh Canh Hoang, Tran Quang Phuc, Nguyen Luong Tinh, Van Dung Nguyen, Thuong Tran Thi, Ngan Vuong, Viet Long Bui, Doanh Nguyen-Ngoc

## Abstract

**Background:** Eosinophilia often raises suspicion of helminth infection, but its value in residents of areas endemic for *Clonorchis sinensis* is unclear. We assessed how the percentage of peripheral blood eosinophils relates to the status and intensity of small liver fluke infection.

**Methods:** This cross-sectional study included 775 residents of Bao Ai and Xuan Long communes around Thac Ba Lake, Yen Bai Province, Vietnam, in late 2025. Each participant had one Kato-Katz smear and one Giemsa-stained thin blood smear, on which eosinophils were counted among 100 leukocytes. Serum anti-*Fasciola* antibodies were measured by enzyme-linked immunosorbent assay. Analyses used rank-based tests, binomial regression and receiver operating characteristic analysis.

**Results:** Small liver fluke eggs were found in 356 participants (45.9%). The median eosinophil percentage was 4% (interquartile range 2–6%) in infected and 3% (2–5%) in uninfected participants (P<0.001) and differed across intensity groups (P<0.001). After adjustment for age, sex, commune, hookworm infection and *Fasciola* serostatus, the mean eosinophil percentage was 1.26 times as high in infected as in uninfected participants (95% confidence interval 1.12–1.43); among infected participants, it was 1.24 times as high (1.14–1.34) per one-unit increase in log-transformed eggs per gram of faeces. The area under the curve was 0.62 (0.58–0.65); at ≥4%, sensitivity and specificity were 58.4% and 58.2%.

**Conclusion:** In this community, eosinophil percentage was only slightly higher in infected residents and discriminated infection status poorly. A low eosinophil percentage does not rule out infection, and stool examination remains necessary.

## Introduction

Clonorchiasis is a food-borne trematodiasis caused by *Clonorchis sinensis* and acquired by eating raw or undercooked freshwater fish. It occurs mainly in East Asia, and chronic infection leads to hepatobiliary disease, the most serious outcome being cholangiocarcinoma (1). The International Agency for Research on Cancer classifies *C. sinensis* as carcinogenic to humans (Group 1) (2). Diagnosis relies mainly on stool examination, and the Kato-Katz technique on fresh stool is the most widely used method (1).

In northern Vietnam, a survey in four communes of Yen Bai and Thanh Hoa provinces found a prevalence of 40.4%, ranging from 26.5% to 53.3% between communes (3). Several wild fish species in Thac Ba reservoir, Yen Bai Province, carry *C. sinensis* metacercariae at high prevalence (4), and a separate survey in three lakeside communes in 2019 found small trematode eggs in 47.4% of residents (5). In 2020, within the national project from which the present data were derived, small liver fluke infection was common in Bao Ai and Xuan Long communes (6), and adult flukes recovered from residents of Xuan Long were identified as *C. sinensis* by morphology and *cox1* sequencing (7).

Helminths are the main infectious cause of peripheral blood eosinophilia, and *Clonorchis* is listed among the causes of chronic eosinophilia (8). Wang et al. found increased eosinophils in 59 of 60 patients infected with *C. sinensis* alone; however, these patients had been examined because clonorchiasis was suspected (9). In a study of 4,628 people in Foshan, China, which focused on cholelithiasis, Xie et al. reported a positive correlation between eosinophil count and log-transformed egg count (10). We found no published community survey from Vietnam in which stool examination and differential leukocyte counts were performed in the same individuals. It is therefore unclear to what extent eosinophils reflect infection among residents of such areas.

This study aimed to determine the association between peripheral blood eosinophil percentage and the status and intensity of small liver fluke infection among residents of two communes around Thac Ba Lake, Yen Bai Province, in 2025.

## Materials and Methods

### Study area and design

This cross-sectional study was conducted in October–November 2025 (11) in Bao Ai and Xuan Long communes, Yen Bai Province, on the shore of Thac Ba Lake, where residents still eat raw fish (6). The data were collected within the ministerial-level project “Study on epidemiological characteristics and species composition of small liver flukes in Phu Yen and Yen Bai provinces and results of control interventions (2020–2023)” (7).

### Sample size and sampling

The sample size for each commune was estimated with the formula for a single proportion with finite population correction (expected proportion 0.5, absolute precision 0.05, 95% confidence, commune population 5,000), giving a minimum of 357 participants (11); this calculation concerned prevalence, and the present analysis is a secondary analysis with no separate power calculation. Households were selected by systematic random sampling from the household list of each commune (6). Residents who lived in the communes and gave consent were eligible (11); a total of 775 residents took part (300 in Bao Ai and 475 in Xuan Long), all of whom had stool, blood smear, serology and questionnaire data and were included in this analysis. Enrolment in Bao Ai fell short of the planned sample size. Stool and serology results of these 775 participants have been reported elsewhere (11).

### Laboratory methods

One Kato-Katz thick smear was prepared from each stool sample using a 41.7 mg template (12), and small liver fluke egg counts were multiplied by 24 to obtain eggs per gram of faeces (EPG). Eggs of hookworm, *Ascaris lumbricoides* and *Trichuris trichiura* were recorded on the same smear. A single smear is less sensitive than multiple smears, particularly in light infections (13). Infection was defined on the basis of small liver fluke egg morphology. Minute intestinal flukes of the family Heterophyidae also occur around Thac Ba Lake, and their eggs are also smaller than 50 µm. The 2019 survey therefore recorded both as small trematode eggs (5). However, adult liver flukes recovered after treatment from residents of lakeside communes, including Bao Ai, in 2019 (5) and from residents of Xuan Long in 2020 (7) were all identified as *C. sinensis*. Infection intensity was classified as light (<1,000 EPG), moderate (1,000–10,000 EPG) or heavy (>10,000 EPG) (14); the same classes have been applied to *C. sinensis* (15) and in the earlier survey at Thac Ba Lake (5).

A thin blood smear was prepared from each participant, stained with Giemsa and examined under a light microscope; eosinophils were counted among 100 leukocytes, so that the count equals the eosinophil percentage. Absolute eosinophil counts were not available; eosinophilia was therefore not defined, because the consensus definition of eosinophilia is based on the absolute eosinophil count (16).

Three millilitres of venous blood were collected from each participant, and serum was tested for anti-*Fasciola* antibodies with the Ab-ELISA kit (Cortez) (11). Samples with an optical density of 0.3 or above were considered positive. Seropositivity indicates the presence of antibodies, not necessarily active infection, and cross-reactivity between Fasciola and small liver fluke antigens is possible. *Fasciola* seropositivity was included as a covariate because anti-*Fasciola* antibodies have been detected among residents of Yen Bai and Thanh Hoa provinces (17).

### Statistical analysis

Data were analysed with Stata 14 (StataCorp, College Station, TX, USA). There were no missing values in the variables analysed. Prevalence figures describe the study sample and are not weighted estimates for the population of the two communes. Because eosinophil percentage was right-skewed, it is presented as median (interquartile range, IQR), with mean ± standard deviation (SD) also given for comparison with other studies. Distributions were compared between two groups with the Mann-Whitney test (18) and across four intensity groups (uninfected, light, moderate, heavy) with the Kruskal-Wallis test (19), with the epsilon-squared estimate, ε^2^ = H/(n − 1), as the effect size (20). Pairwise comparisons were then made with Dunn’s test (21), with P values adjusted for all six pairs by Holm’s method (22). The correlation between eosinophil percentage and EPG among infected participants was assessed with Spearman’s rank correlation coefficient (23). Proportions were compared with the χ^2^ test (24).

Because the outcome was the number of eosinophils among 100 leukocytes, multivariable analysis used a generalized linear model with a binomial distribution (100 trials) and log link, with overdispersion corrected by the Pearson statistic (quasi-binomial approach) (25): coefficients were estimated by maximum likelihood, standard errors were multiplied by the square root of the dispersion parameter (Pearson χ^2^ divided by residual degrees of freedom), and 95% confidence intervals (CI) were derived from the scaled standard errors (Stata glm with family(binomial 100), link(log) and scale(x2)). The exponentiated coefficient, exp(β), is the ratio of mean eosinophil percentages. Model 1 included infection status; Model 2 was restricted to the 356 infected participants and included log_10_(EPG + 1). Both models were adjusted for age (per 10 years), sex, commune, hookworm infection and *Fasciola* serostatus. Adding a quadratic age term did not improve Model 1 (P=0.865) and did not change the estimate for infection. Supplementary analyses comprised an infection × commune interaction term, a model restricted to 688 participants free of the other infections detected, and a linear model of ln(eosinophil percentage + 1). Sensitivity analyses omitted Fasciola serostatus, used standard errors clustered by village, excluded participants with no eosinophils among 100 leukocytes, and fitted a beta-binomial model with a logit link (odds ratios).

The ability of eosinophil percentage to discriminate infected from uninfected participants was assessed with the area under the receiver operating characteristic curve (AUC), with 95% CI by DeLong’s method (26). Sensitivity, specificity and Youden’s index (27) were calculated at each cut-off, with a single Kato-Katz smear as the reference. As the cut-off with the highest Youden’s index was chosen from the same data, it is exploratory. P<0.05 was considered statistically significant.

### Ethical considerations

The study was approved by the Ethics Committee in Biomedical Research of [institution removed for blind review] [need to confirmed] (6). All participants were informed of the study aims and procedures and gave written informed consent. Infected participants were treated free of charge with praziquantel 75 mg/kg in three divided doses according to the guidelines of the Ministry of Health.

## Results

Characteristics of the 775 participants are given in Table 1. Small liver fluke eggs were more frequently found in Xuan Long than in Bao Ai, whereas EPG among infected participants did not differ between the communes.

**Table 1:** Characteristics of participants and parasitic infections by commune, Thac Ba Lake, Vietnam, 2025.

| **Characteristic** | **Bao Ai (n=300)** | **Xuan Long (n=475)** | **Total (n=775)** | **Test statistic** | ***P*** |
|---|---|---|---|---|---|
| Male, n (%) | 113 (37.7) | 211 (44.4) | 324 (41.8) | χ<sup>2</sup>=3.45 | 0.063 |
| Age (yr), median (IQR) | 48 (37–59) | 45 (36–54) | 47 (36–57) | *Z*=3.22 | 0.001 |
| Eosinophils (%), median (IQR) | 3 (1–5) | 4 (2–5) | 3 (2–5) | *Z*=5.24 | <0.001 |
| Small liver fluke infection, n (%) | 82 (27.3) | 274 (57.7) | 356 (45.9) | χ<sup>2</sup>=68.20 | <0.001 |
| EPG in infected, median (IQR) | 192 (120–1,038) | 348 (96–1,494) | 288 (96–1,440) | *Z*=1.11 | 0.268 |
| Hookworm, n (%) | 18 (6.0) | 25 (5.3) | 43 (5.5) | χ<sup>2</sup>=0.19 | 0.663 |
| *Trichuris trichiura*, n (%) | 0 | 3 (0.6) | 3 (0.4) | – | – |
| *Ascaris lumbricoides*, n (%) | 0 | 3 (0.6) | 3 (0.4) | – | – |
| Anti-*Fasciola* antibodies, n (%) | 18 (6.0) | 20 (4.2) | 38 (4.9) | χ<sup>2</sup>=1.26 | 0.261 |

*IQR: interquartile range; EPG: eggs per gram of faeces. χ<sup>2</sup>: chi-squared test; Z: Mann-Whitney test (absolute value of the normal approximation).*

Infected participants had higher eosinophil percentages than uninfected participants, whereas no difference was found by hookworm infection or *Fasciola* serostatus (Table 2).

**Table 2:** Eosinophil percentage by infection status (n=775)

| **Infection** | **Infected/positive** |  |  | **Uninfected/negative** |  |  | ***P*<sup>a</sup>** |
|  | **n** | **Mean ± SD** | **Median (IQR)** | **n** | **Mean ± SD** | **Median (IQR)** |  |
|---|---|---|---|---|---|---|---|
| Small liver fluke | 356 | 4.51 ± 3.40 | 4 (2–6) | 419 | 3.31 ± 2.64 | 3 (2–5) | <0.001 |
| Hookworm | 43 | 4.19 ± 2.63 | 4 (2–5) | 732 | 3.84 ± 3.10 | 3 (2–5) | 0.179 |
| Anti-*Fasciola* antibodies | 38 | 5.24 ± 4.50 | 4 (2–7) | 737 | 3.79 ± 2.97 | 3 (2–5) | 0.149 |

*<sup>a</sup>Mann-Whitney test. SD: standard deviation; IQR: interquartile range.*

Eosinophil percentage differed across the four intensity groups (Table 3). It was higher in light than in no infection and in moderate than in light infection, but the difference between heavy and moderate infection was not statistically significant. Among infected participants, eosinophil percentage correlated positively with EPG.

**Table 3:** Eosinophil percentage by intensity of small liver fluke infection (n=775)

| **Intensity (EPG)** | **n** | **Mean ± SD** | **Median (IQR)** | ***P* vs. preceding group<sup>a</sup>** |
|---|---|---|---|---|
| Uninfected | 419 | 3.31 ± 2.64 | 3 (2–5) | – |
| Light (<1,000) | 248 | 3.96 ± 2.78 | 4 (2–5) | 0.003 |
| Moderate (1,000–10,000) | 70 | 5.14 ± 3.39 | 4 (3–7) | 0.024 |
| Heavy (>10,000) | 38 | 6.92 ± 5.44 | 6 (5–8) | 0.064 |
| Kruskal-Wallis test, four groups | 775 | H(3)=51.61; ε<sup>2</sup>=0.067 | *P*<0.001 |  |
| Spearman correlation with EPG, infected | 356 | rho=0.230 | *P*<0.001 |  |

*Intensity classes according to Maleewong et al. (14). <sup>a</sup>Dunn's test with Holm adjustment for six comparisons (21, 22); the remaining pairs (uninfected vs. moderate, uninfected vs. heavy, light vs. heavy) all had P<0.001. ε<sup>2</sup>=H/(n − 1) (20). EPG: eggs per gram of faeces; SD: standard deviation; IQR: interquartile range.*

After adjustment, the mean eosinophil percentage was higher in infected than in uninfected participants, and among infected participants it increased with log_10_(EPG + 1) (Table 4). *Fasciola* seropositivity was associated with a higher eosinophil percentage in Model 1 but not among infected participants (Model 2).

**Table 4:** Factors associated with eosinophil percentage in multivariable binomial regression.

| **Variable** | **Model 1, all participants (n=775)** |  | **Model 2, infected participants (n=356)** |  |
|  | **exp(β) (95% CI)** | ***P*** | **exp(β) (95% CI)** | ***P*** |
|---|---|---|---|---|
| Small liver fluke infection | 1.26 (1.12–1.43) | <0.001 | – | – |
| log<sub>10</sub>(EPG + 1), per unit | – | – | 1.24 (1.14–1.34) | <0.001 |
| Age, per 10 years | 0.97 (0.93–1.01) | 0.140 | 0.97 (0.92–1.04) | 0.404 |
| Female (vs. male) | 0.92 (0.82–1.03) | 0.150 | 0.95 (0.82–1.11) | 0.518 |
| Xuan Long (vs. Bao Ai) | 1.18 (1.04–1.33) | 0.009 | 1.24 (1.03–1.50) | 0.025 |
| Hookworm infection | 1.14 (0.90–1.43) | 0.272 | 1.01 (0.72–1.42) | 0.955 |
| Anti-*Fasciola* antibodies | 1.46 (1.17–1.81) | 0.001 | 1.17 (0.81–1.71) | 0.402 |
| Dispersion parameter | 2.39 |  | 2.37 |  |

*Outcome: number of eosinophils among 100 leukocytes; binomial model with log link, corrected for overdispersion (25). exp(β): ratio of mean eosinophil percentages; one unit of log<sub>10</sub>(EPG + 1) corresponds to a tenfold increase in (EPG + 1). exp(β) is neither a risk ratio for infection nor a ratio of the numbers of people with raised eosinophils. CI: confidence interval; EPG: eggs per gram of faeces.*

The association between infection and eosinophil percentage did not differ significantly between the communes, remained statistically significant among participants free of the other infections detected, and was in the same direction in the linear model (Table 5). The estimate for infection was similar when Fasciola serostatus was omitted (ratio 1.25, 95% CI 1.11-1.42), with standard errors clustered by village (1.26, 1.12-1.43), after excluding participants with no eosinophils (1.28, 1.15-1.42) and in the beta-binomial model (odds ratio 1.21, 1.07-1.36); among infected participants the estimate per unit of log10(EPG + 1) was likewise unchanged (1.24, 1.14-1.35; 1.24, 1.15-1.34; 1.23, 1.15-1.32; and 1.21, 1.12-1.32, respectively).

**Table 5:**
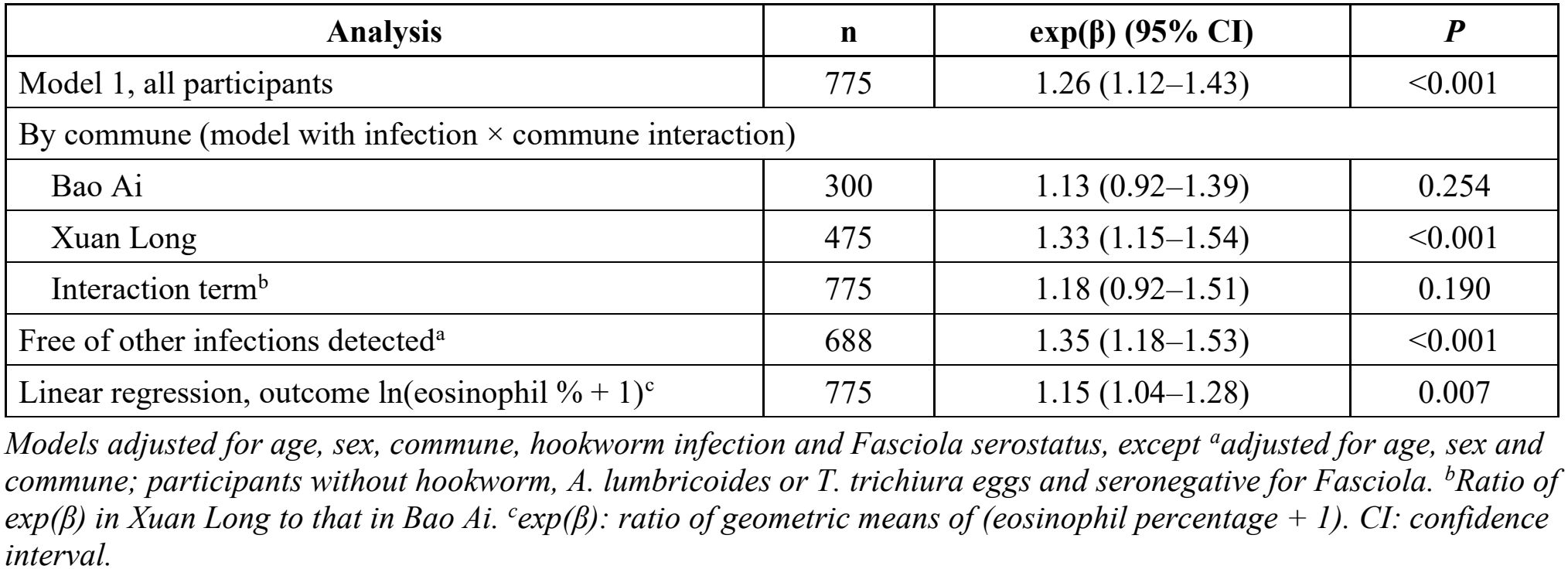
Supplementary analyses of the association between small liver fluke infection and eosinophil percentage.

| **Analysis** | **n** | **exp(β) (95% CI)** | ***P*** |
|---|---|---|---|
| Model 1, all participants | 775 | 1.26 (1.12–1.43) | <0.001 |
| By commune (model with infection × commune interaction) |  |  |  |
| Bao Ai | 300 | 1.13 (0.92–1.39) | 0.254 |
| Xuan Long | 475 | 1.33 (1.15–1.54) | <0.001 |
| Interaction term<sup>b</sup> | 775 | 1.18 (0.92–1.51) | 0.190 |
| Free of other infections detected<sup>a</sup> | 688 | 1.35 (1.18–1.53) | <0.001 |
| Linear regression, outcome ln(eosinophil % + 1)<sup>c</sup> | 775 | 1.15 (1.04–1.28) | 0.007 |

*Models adjusted for age, sex, commune, hookworm infection and Fasciola serostatus, except <sup>a</sup>adjusted for age, sex and commune; participants without hookworm, A. lumbricoides or T. trichiura eggs and seronegative for Fasciola. <sup>b</sup>Ratio of exp(β) in Xuan Long to that in Bao Ai. <sup>c</sup>exp(β): ratio of geometric means of (eosinophil percentage + 1). CI: confidence interval.*

Eosinophil percentage discriminated poorly between infected and uninfected participants; no cut-off achieved both sensitivity and specificity above 60% (Table 6).

**Table 6:**
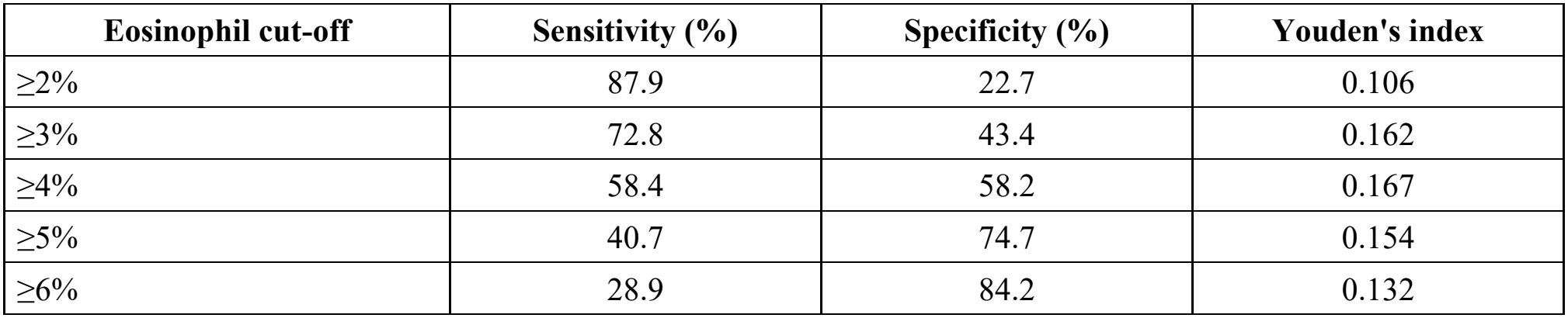
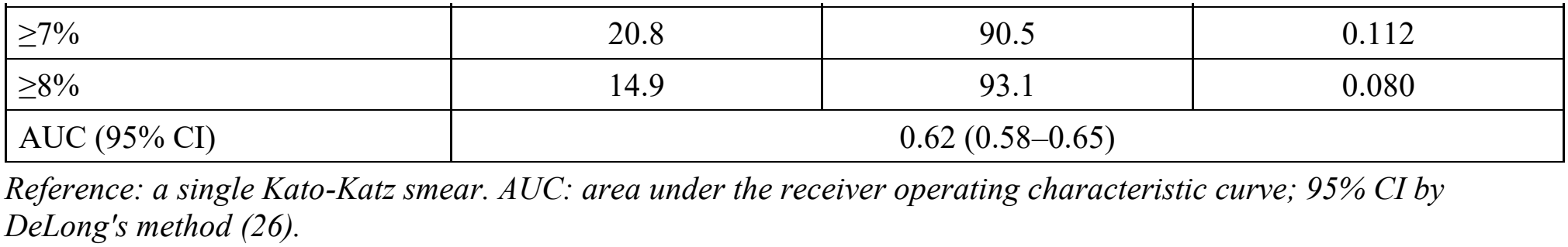
Discrimination of small liver fluke infection by eosinophil percentage (n=775)

## Discussion

In these two endemic communes, residents with small liver fluke infection had a higher eosinophil percentage than uninfected residents, and eosinophils tended to rise with infection intensity. The association persisted after adjustment for age, sex, commune, hookworm infection and *Fasciola* serostatus, was consistent across two modelling approaches, and remained statistically significant among participants free of the other infections detected. Other causes of eosinophilia were not examined, however, so the association cannot be regarded as fully independent.

The difference was small: the median was only one percentage point higher, the adjusted mean was about 26% higher, ε^2^ was 0.067 and the AUC was 0.62. This contrasts with clinical data in which 59 of 60 patients infected with *C. sinensis* alone had increased eosinophils (9). The difference probably reflects the populations studied: patients in that study had been examined because clonorchiasis was suspected, whereas most infected residents in our survey had light infections (248 of 356, 69.7%; median 288 EPG). In helminth infections, eosinophilia is usually most marked early, during larval migration through tissues, and declines thereafter (8); in a large outbreak of acute *Opisthorchis felineus* infection in Italy, eosinophilia was among the most frequent laboratory findings (28). Raw fish is commonly eaten around Thac Ba Lake (5, 6), and many infected residents may have long-standing or repeated infections; this remains a hypothesis, because a cross-sectional design cannot establish the duration of infection.

Xie et al. reported a correlation coefficient of 0.95 between eosinophil count and log-transformed egg count in a study focused on cholelithiasis (10), much higher than the coefficient of 0.23 in our study. Part of this difference may arise because that study used absolute eosinophil counts, whereas we had only percentages, which also depend on the total leukocyte count. In addition, each participant had only one Kato-Katz smear and one blood smear, and random error in both EPG and eosinophil percentage attenuates the observed association. Even so, among infected participants the mean eosinophil percentage was 1.24 times as high for each one-unit increase in log_10_(EPG + 1), that is, per tenfold increase in (EPG + 1); the difference between heavy and moderate infection was not statistically significant, possibly because only 38 participants had heavy infection.

The cut-off with the highest Youden’s index (4% or more) correctly classified only about 58% of infected and 58% of uninfected participants, and at 7% or more specificity reached 90.5% while about 80% of infected participants were missed. This cut-off was derived from the same data and needs validation elsewhere, and the AUC reflects discrimination against a single Kato-Katz smear rather than true infection status. Nevertheless, with an AUC of 0.62, a low eosinophil percentage cannot exclude small liver fluke infection in residents of endemic areas, so stool examination remains necessary, and a history of raw fish consumption should be considered alongside it. Conversely, a high eosinophil percentage in such residents should prompt stool examination.

*Fasciola* seropositivity was associated with a higher eosinophil percentage in Model 1 but not in the unadjusted comparison or among infected participants. With only 38 seropositive participants, and because seropositivity indicates antibodies rather than active infection, this finding should be interpreted with caution. Because anti-Fasciola antibodies may cross-react with small liver fluke antigens, adjustment for them may partly adjust for infection itself; the association with infection was, however, similar among seronegative participants free of the other infections detected (Table 5).

After adjustment, eosinophil percentage was higher in Xuan Long than in Bao Ai, and more participants in Bao Ai than in Xuan Long had no eosinophils among 100 leukocytes (66/300 vs. 34/475). This may reflect biological differences between the two populations, differences in smear preparation and staining, or differences between readers; our data cannot distinguish between these explanations. The association between infection and eosinophil percentage was significant in Xuan Long but not in Bao Ai; however, the interaction test did not show a difference between the communes, so a difference cannot be inferred from the commune-specific P values.

This study has limitations. First, only one Kato-Katz smear was examined per person; a single smear is less sensitive than multiple smears (13), so some light infections may have been classified as uninfected and intensity may have been misclassified near the 1,000 and 10,000 EPG thresholds, which usually weakens associations. Small liver fluke eggs are also difficult to distinguish from those of minute intestinal flukes present in the area (5); although adult flukes recovered in both communes were *C. sinensis* (5, 7), species was not determined for each infected participant. Second, eosinophils were counted among 100 leukocytes on one smear. If the true percentage is 4%, the probability of observing no eosinophil among 100 cells is about 1.7%, so some zero values may result from sampling error, and differences of one or two percentage points should be interpreted with caution. Cells on the same smear are not fully independent trials, and the overdispersion correction only partly addresses this; counts also depend on smear quality and the reader, and inter-reader agreement was not assessed. Third, absolute eosinophil counts were not available, so the consensus definition of eosinophilia could not be applied (16). Fourth, other causes of eosinophilia, such as *Strongyloides, Toxocara* or allergic disease, were not investigated. Fifth, participants were selected by household, but household identifiers were not available, so clustering within households was not taken into account and confidence intervals may be too narrow. Finally, enrolment in Bao Ai was below the planned sample size, which reduced precision for that commune, and the cross-sectional design does not allow changes in eosinophils after treatment to be assessed.

## Conclusion

In two communes around Thac Ba Lake in 2025, residents with small liver fluke infection had a slightly higher eosinophil percentage than uninfected residents, and the percentage tended to rise with infection intensity. The increase was small and discrimination was poor, so eosinophil percentage cannot replace stool examination, and a low percentage does not rule out infection in endemic areas. Future studies should measure absolute eosinophil counts, examine several Kato-Katz smears, record household identifiers and follow eosinophils after treatment.

## Data Availability

All data produced in the present study are available upon reasonable request to the authors

## Acknowledgements

We thank the residents of Bao Ai and Xuan Long communes and the staff of the commune health stations for their participation and support. This work was funded by the Ministry of Health of Vietnam.

## References

1. Qian MB, Utzinger J, Keiser J, Zhou XN. Clonorchiasis. Lancet. 2016; 387(10020):800–10. doi:10.1016/S0140-6736(15)60313-0

2. Bouvard V, Baan R, Straif K, et al. A review of human carcinogens—Part B: biological agents. Lancet Oncol. 2009; 10(4):321–2. doi:10.1016/S1470-2045(09)70096-8

3. Nguyen TTB, Dermauw V, Dahma H, et al. Prevalence and risk factors associated with Clonorchis sinensis infections in rural communities in northern Vietnam. PLoS Negl Trop Dis. 2020; 14(8):e0008483. doi:10.1371/journal.pntd.0008483

4. Bui TN, Pham TT, Nguyen NT, et al. The importance of wild fish in the epidemiology of Clonorchis sinensis in Vietnam. Parasitol Res. 2016; 115(9):3401–8. doi:10.1007/s00436-016-5100-8

5. Nguyen QT, Hoang QV, Do HN, Dao TTH, Do TD. Fish borne trematode infection in Thac Ba lake – northern Vietnam: hyperendemic issue and variety associated risk factors. J Malar Parasit Dis Control. 2022; 6(132):52–64.

6. Khong MQ, Nguyen QT, Do NA, et al. Current situation of small liver fluke infection in human and animals in Yen Bai and Phu Yen provinces. Vietnam J Community Med. 2025; 66(Special Issue 3):34–40. [In Vietnamese] doi: 10.52163/yhc.v66iCĐ3.2124

7. Khong MQ, Nguyen QT, Do TD, Nguyen LT, Do TH, Do NA. Identification of species and genetic diversity analysis of cox1 of small liver flukes isolated from humans in a commune in Yen Bai province in 2020. J Mil Pharmaco-Med. 2025; 50(1):26–36. [In Vietnamese] doi:10.56535/jmpm.v50i1.1019

8. O’Connell EM, Nutman TB. Eosinophilia in infectious diseases. Immunol Allergy Clin North Am. 2015; 35(3):493–522. doi:10.1016/j.iac.2015.05.003

9. Wang KX, Zhang RB, Cui YB, Tian Y, Cai R, Li CP. Clinical and epidemiological features of patients with clonorchiasis. World J Gastroenterol. 2004; 10(3):446–8. doi:10.3748/wjg.v10.i3.446

10. Xie W, Deng Y, Chen S, Yang Q. Association between eosinophil count and cholelithiasis among a population with Clonorchis sinensis infection in Foshan City, China. J Helminthol. 2020; 94:e107. doi:10.1017/S0022149X19001019

11. Nguyen QT, Do TD, Hoang QV. Status of human fascioliasis and associated factors in Phu Yen and Yen Bai provinces, 2020. J Malar Parasit Dis Control. 2022; 5(131):21–9. [In Vietnamese]

12. Katz N, Chaves A, Pellegrino J. A simple device for quantitative stool thick-smear technique in Schistosomiasis mansoni. Rev Inst Med Trop Sao Paulo. 1972; 14(6):397–400.

13. Qian MB, Yap P, Yang YC, et al. Accuracy of the Kato-Katz method and formalin-ether concentration technique for the diagnosis of Clonorchis sinensis, and implication for assessing drug efficacy. Parasit Vectors. 2013; 6:314. doi:10.1186/1756-3305-6-314

14. Maleewong W, Intapan P, Wongwajana S, et al. Prevalence and intensity of Opisthorchis viverrini in rural community near the Mekong River on the Thai-Laos border in northeast Thailand. J Med Assoc Thai. 1992; 75(4):231–5.

15. Qian MB, Yap P, Yang YC, et al. Efficacy and safety of tribendimidine against Clonorchis sinensis. Clin Infect Dis. 2013; 56(7):e76–82. doi:10.1093/cid/cis1011

16. Valent P, Klion AD, Horny HP, et al. Contemporary consensus proposal on criteria and classification of eosinophilic disorders and related syndromes. J Allergy Clin Immunol. 2012; 130(3):607–12.e9. doi:10.1016/j.jaci.2012.02.019

17. Nguyen TTB, Dahma H, Dermauw V, et al. Seroprevalence and associated risk factors of human fascioliasis in Yen Bai and Thanh Hoa provinces, Vietnam. Parasitol Int. 2026; 112:103219. doi:10.1016/j.parint.2025.103219

18. Mann HB, Whitney DR. On a test of whether one of two random variables is stochastically larger than the other. Ann Math Stat. 1947; 18(1):50–60. doi:10.1214/aoms/1177730491

19. Kruskal WH, Wallis WA. Use of ranks in one-criterion variance analysis. J Am Stat Assoc. 1952; 47(260):583–621. doi:10.1080/01621459.1952.10483441

20. Tomczak M, Tomczak E. The need to report effect size estimates revisited. An overview of some recommended measures of effect size. Trends Sport Sci. 2014; 21(1):19–25.

21. Dunn OJ. Multiple comparisons using rank sums. Technometrics. 1964; 6(3):241–52. doi:10.1080/00401706.1964.10490181

22. Holm S. A simple sequentially rejective multiple test procedure. Scand J Stat. 1979; 6(2):65–70.

23. Spearman C. The proof and measurement of association between two things. Am J Psychol. 1904; 15(1):72–101. doi:10.2307/1412159

24. Pearson K. On the criterion that a given system of deviations from the probable in the case of a correlated system of variables is such that it can be reasonably supposed to have arisen from random sampling. Philos Mag. 1900; 50(302):157–75. doi:10.1080/14786440009463897

25. McCullagh P, Nelder JA. Generalized linear models. 2nd ed. London: Chapman & Hall; 1989.

26. DeLong ER, DeLong DM, Clarke-Pearson DL. Comparing the areas under two or more correlated receiver operating characteristic curves: a nonparametric approach. Biometrics. 1988; 44(3):837–45. doi:10.2307/2531595

27. Youden WJ. Index for rating diagnostic tests. Cancer. 1950; 3(1):32–5. doi: 10.1002/1097-0142(1950)3:1<32::AID-CNCR2820030106>3.0.CO;2-3

28. Traverso A, Repetto E, Magnani S, et al. A large outbreak of Opisthorchis felineus in Italy suggests that opisthorchiasis develops as a febrile eosinophilic syndrome with cholestasis rather than a hepatitis-like syndrome. Eur J Clin Microbiol Infect Dis. 2012; 31(6):1089–93. doi:10.1007/s10096-011-1411-y

